# Effects of claim-level verification on error detection in medical responses generated by large language models

**DOI:** 10.64898/2026.12.13.26370308

**Authors:** Heonchang Yi, Seungbeom Choi, Jeyun Jo, Sangyul Baik

**Affiliations:** Department of Systems Management, Sungkyunkwan University (SKKU), Suwon 16419, Republic of Korea; Department of Mechanical Engineering, Sungkyunkwan University (SKKU), Suwon 16419, Republic of Korea; School of Pharmacy, Sungkyunkwan University (SKKU), Suwon 16419, Republic of Korea

**Author notes:** These authors contributed equally to this work (Heonchang Yi, Seungbeom Choi).

**Keywords:** Medical large language models, Claim verification, Evidence retrieval, Factual grounding

## Abstract

Large language models (LLMs) can integrate multiple medical claims into a single response. Even when most claims are supported by biomedical evidence, errors in individual details, such as drug dosage or patient eligibility, may influence treatment decisions. The influence of evaluation granularity on error detection under identical evidence conditions remains unclear. Here we show that claim-level verification improves the detection of errors introduced into medical statements. We developed Claim-Level Grounding Verification (CGV) to decompose medical responses into independently verifiable claims and assess each against evidence retrieved from PubMed. Across 100 sentences containing a single injected error, claim-level verification increased detection sensitivity from 50% to 92%, identifying 88% of the errors missed by sentence-level evaluation. In a separate benchmark, extending the detection criterion to include insufficiently supported and unverified claims increased recall from 0.480 to 0.940 while reducing precision from 1.000 to 0.839. Among 229 evaluable claims generated by three LLMs, 72.9% were supported, 24.5% were insufficiently supported, and 2.6% were contradicted. These findings provide an empirical basis for selecting evaluation units and evidence criteria according to whether the objective is to detect explicit contradictions or identify claims requiring further review.

## Introduction

Large language models (LLMs) can integrate information from diverse sources to generate responses tailored to user queries and conversational context. Their potential applications in health care include medical information retrieval, clinical documentation, patient communication, and clinical decision support[1–6]. This ability allows LLMs to present related information within a single response, ranging from the causes and symptoms of a disease to treatment options and medication use. However, the extent to which medical evidence supports individual statements within a response may vary. For example, a response may accurately describe the mechanism of action and therapeutic effects of a drug while providing information about its dosage or the patient populations for which it is indicated that is inconsistent with available evidence. Even when most of the information in a response is accurate, individual errors may influence decisions regarding treatment selection and medication use. Evaluating the reliability of medical LLMs therefore requires assessing the overall accuracy of their responses and identifying errors in individual statements.

Existing approaches to evaluating the factual accuracy of LLM-generated information include using a separate language model to assess the validity of a response and examining the consistency of multiple responses generated for the same question[6–13]. However, consistent responses may contain the same factual errors. Assessing whether generated information is consistent with established medical knowledge therefore requires comparison with external evidence. Retrieval-based approaches facilitate this comparison by identifying relevant literature and providing the sources underlying each assessment[14,15]. Nevertheless, evidence supporting one component of a sentence may not extend to other components. To address this issue, methods have been developed to decompose generated text into independently verifiable statements, referred to as atomic claims, and assess the evidence supporting each claim[16–18]. In health care, these approaches have been applied to evaluating medical responses against biomedical literature, verifying clinical summaries against electronic health records, and assessing the evidential support of retrieval-augmented responses[19–21].

Claim-level verification allows researchers to quantify the proportion of claims supported by evidence and identify the evidence underlying each judgment. However, this proportion alone does not establish whether errors within a sentence would also be detected through sentence-level evaluation or would become apparent only when individual claims are assessed separately. When a sentence contains multiple claims, evidence supporting its main assertion may influence the assessment of accompanying details. Decomposing a sentence into individual claims may also alter the literature retrieved for verification because each claim can serve as a distinct retrieval query. Consequently, when claim-level evaluation identifies additional errors, it may be difficult to determine whether the improvement arises from the retrieval of more relevant evidence or from the separate evaluation of individual claims against the same evidence. Determining how evaluation granularity affects error detection therefore requires a direct comparison of the errors identified by the two approaches using the same sentences and evidence.

Even when the available evidence is held constant, the classification of an error may depend on how the relationship between a claim and its supporting evidence is interpreted. For example, a claim that a drug produces a therapeutic effect in a particular patient population may conflict with findings demonstrating the absence of that effect under comparable conditions. If the retrieved studies were conducted exclusively in other populations, however, their findings may be insufficient to establish the validity of the claim. Although the available evidence fails to support the claim in both cases, the former involves contradictory evidence, whereas the latter reflects insufficient evidence for a judgment. Extending the criteria for further review to include insufficiently supported claims may reveal errors that would otherwise escape detection under a criterion limited to explicit contradictions. However, it may also flag information that has not been established as incorrect. This distinction is particularly relevant to claim-level evaluation, in which insufficient evidence for a single claim may result in the entire sentence being flagged for review. The effect of evaluation granularity on error detection should therefore be interpreted in relation to the criteria used to classify evidential support.

The reliability of claim-level verification also depends on the accuracy with which individual claims are extracted from the original text and evaluated against the retrieved literature. Omitting qualifiers such as patient characteristics or dosing conditions during decomposition can alter the meaning of the original statement. Even when the original meaning is preserved, an incorrect assessment of the extent to which the retrieved evidence supports a claim can lead to an erroneous judgment. Evaluating the performance of these two processes separately is therefore important for interpreting claim-level verification results. Applying the resulting framework to LLM-generated medical responses can further characterize the overall level of evidential support and the distribution of insufficiently supported and contradicted claims across different types of medical information, including diagnosis, treatment, risk, and mechanism of action.

In this study, we investigated how evaluation granularity and evidence classification criteria affect the detection of errors within medical responses generated by LLMs. We developed Claim-Level Grounding Verification (CGV), a framework that decomposes medical responses into independently verifiable claims and assesses each claim against biomedical literature retrieved from PubMed. We examined differences in evidence judgments between sentence-level and claim-level evaluation and compared their ability to detect errors under identical evidence conditions. By distinguishing claims that explicitly contradicted the retrieved evidence from those for which the evidence was insufficient, we assessed how the criteria for flagging claims affected error detection and the proportion of sentences flagged for review. We also evaluated claim extraction and evidence verification separately and applied CGV to medical responses generated by three LLMs to characterize the distribution of evidence judgments across claim types. Our findings provide an empirical basis for selecting evaluation units and evidence classification criteria according to the objectives of medical information verification and for identifying statements that warrant further examination of the available evidence.

## Results

### Effects of evaluation granularity on evidence judgments and error detection

We compared direct sentence-level evaluation with claim-level evaluation to determine how the granularity of verification affected evidence judgments and error detection. The evaluation included 170 sentences, of which 73 were provisionally labeled as problematic and 97 as having no identified problem. Among the 170 sentences evaluated, the two approaches assigned different evidence classifications to 95 sentences (55.9%) (Fig. 2a). Of the 102 sentences classified as supported by direct sentence-level evaluation, 53 (52.0%) were classified as insufficiently supported following claim-level evaluation. In addition, 41 of the 46 sentences (89.1%) initially classified as insufficiently supported were subsequently classified as contradicted. These 41 sentences accounted for 66.1% of all sentences classified as contradicted through claim-level evaluation.

**Fig. 1.**
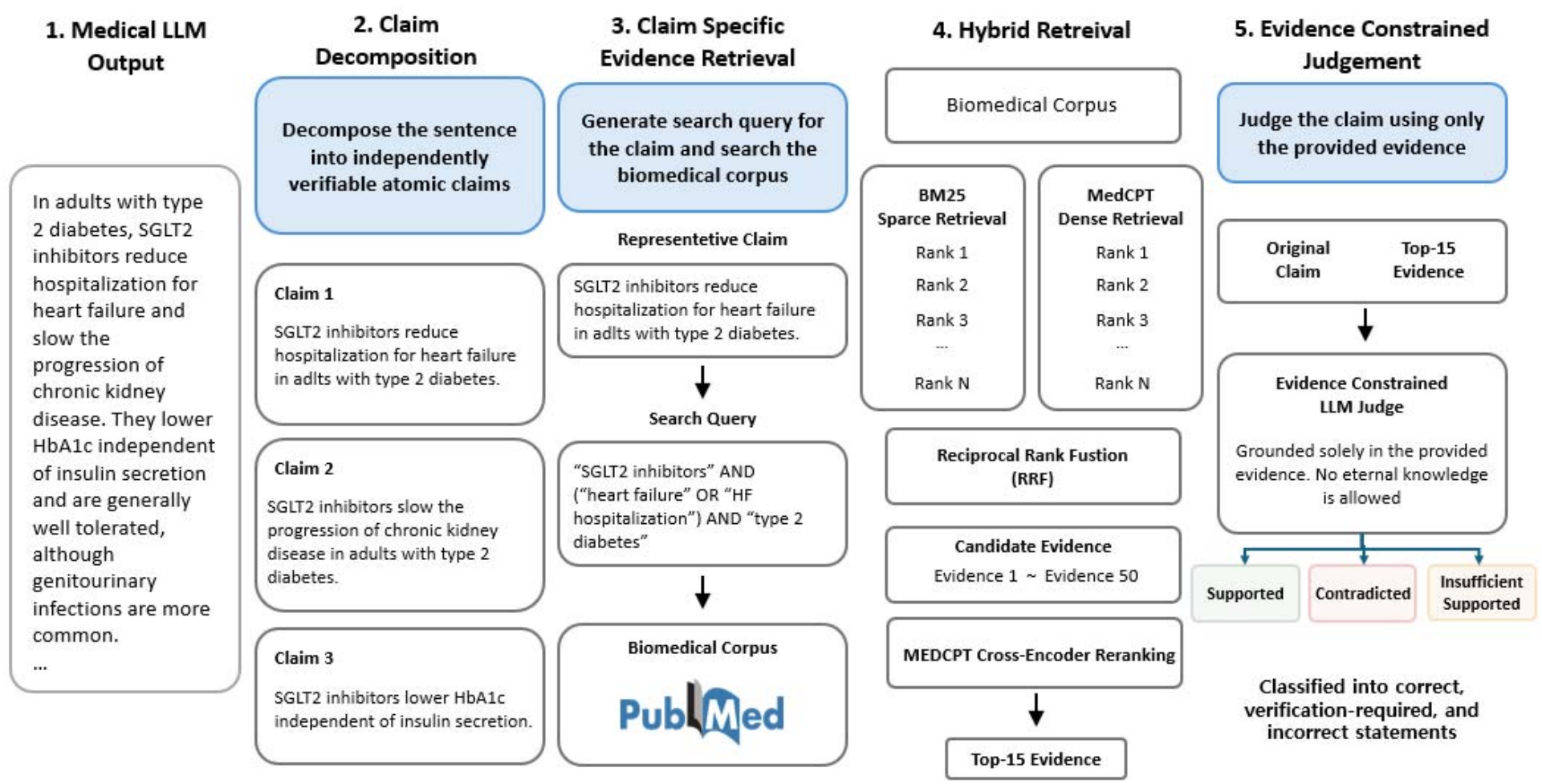
Overview of the Claim-Level Grounding Verification (CGV) framework for medical responses generated by large language models (LLMs)

**Figure 2.**
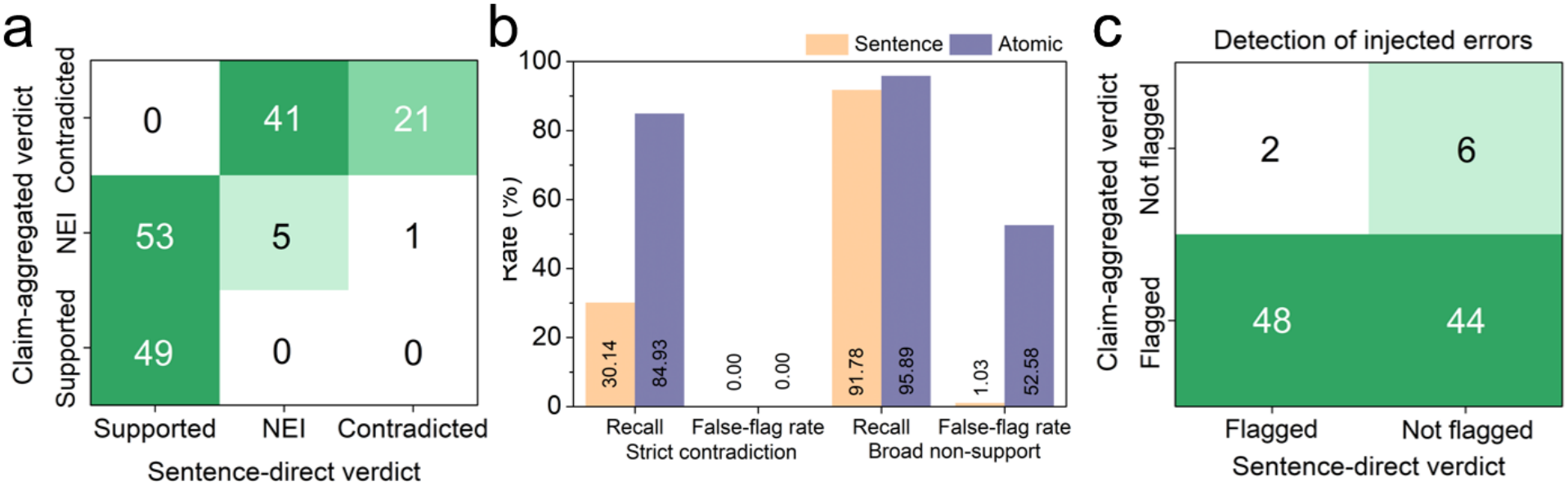
Comparison of sentence-level and claim-level evidence verification. (a) Distribution of direct sentence-level and aggregated claim-level verdicts (n = 170). (b) Recall and false-flag rates under strict contradiction and broad non-support criteria. (c) Paired comparison of injected error detection under identical evidence conditions (n = 100). NEI, not enough information.

The effect of evaluation granularity on error detection varied with the criteria used to flag sentences for review (Fig. 2b). Under the strict contradiction criterion, recall increased from 30.14% for sentence-level evaluation to 84.93% for claim-level evaluation, corresponding to an increase of 54.79 percentage points. Neither approach flagged any of the 97 provisionally negative sentences under the strict criterion. Under the broad non-support criterion, which also included insufficiently supported claims, recall increased from 91.78% to 95.89%, whereas the false-flag rate increased from 1.03% to 52.58%. Thus, the difference in recall between the two evaluation approaches was greater under the strict criterion, while the largest difference in false-flag rates was observed under the broad criterion.

To examine whether differences in error detection persisted when the retrieved evidence was held constant, we evaluated 100 sentences, each containing a single injected error (Fig. 2c). Sentence-level evaluation detected 50 of the 100 errors, whereas claim-level evaluation detected 92. In all 92 sentences flagged through claim-level evaluation, the contradiction was localized to the perturbed claim. None of the 200 unchanged claims within these sentences and the remaining perturbed sentences was classified as contradicted. Both approaches detected 48 errors, and six remained undetected by either approach. Of the 50 errors missed by sentence-level evaluation, 44 (88.0%) were detected through claim-level evaluation. Conversely, only two errors were detected exclusively through sentence-level evaluation. With identical evidence provided to both approaches, claim-level evaluation increased error detection sensitivity by 42 percentage points and reduced the number of undetected errors from 50 to eight.

### Claim decomposition and evidence verification performance

We evaluated claim decomposition and evidence verification separately to assess the performance of each stage of the CGV framework. Across 30 medical responses, 274 atomic claims were extracted and evaluated against 210 reference claims from an AI-annotated audit. Claim extraction achieved a precision of 0.902, recall of 0.929, and F1 score of 0.910 (Fig. 3a). Fidelity and atomicity scores were 0.883 and 0.931, respectively, reflecting the preservation of the original meaning and the decomposition of statements into independently verifiable claims. Verification performance varied across the ten categories evaluated (Fig. 3b). Treatment and risk claims achieved the highest F1 scores of 0.747 and 0.753, respectively, followed by mechanism (0.687) and temporal claims (0.675). Lower F1 scores were observed for population (0.624), numerical (0.615), and testing claims (0.611). Precision exhibited greater variation across categories, ranging from 0.636 to 0.860, whereas recall ranged from 0.616 to 0.758.

**Figure 3.**
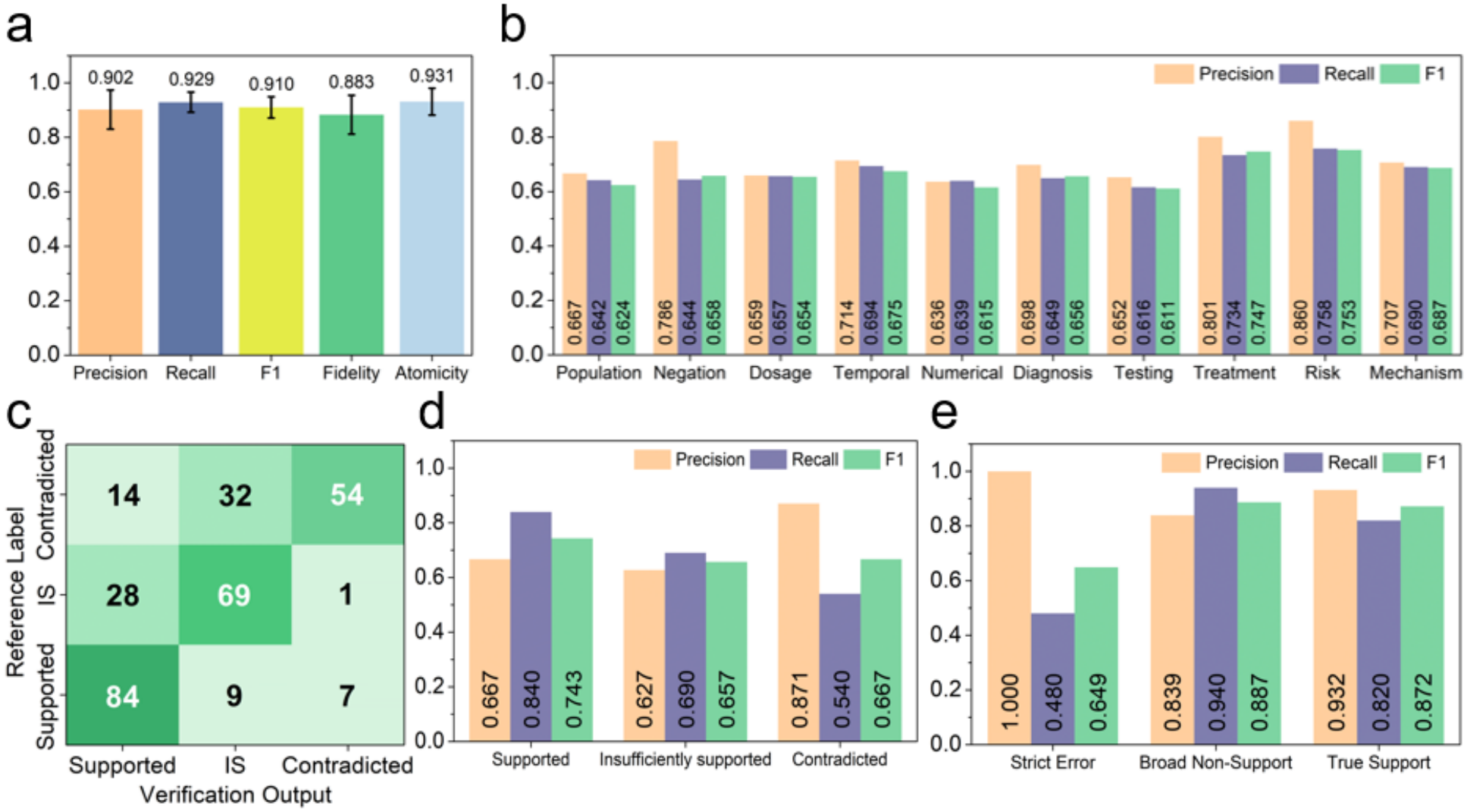
Performance of claim decomposition and evidence verification. (a) Precision, recall, F1 score, fidelity, and atomicity of claim extraction. (b) Macro-averaged precision, recall, and F1 scores across ten claim categories. (c) Confusion matrix of reference labels and predicted evidence classifications. (d) Class-specific precision, recall, and F1 scores. (e) Performance of strict error detection, broad non-support detection, and true support detection. Error bars in (a) represent 95% confidence intervals. IS, insufficiently supported

In a separate fixed-evidence benchmark comprising 300 claims, the verification model correctly classified 207 claims, corresponding to an overall accuracy of 69.0% (Fig. 3c). Two cases with unsuccessful output parsing were retained in the denominator. Of the 100 claims in each reference class, 84 supported, 69 insufficiently supported, and 54 contradicted claims were correctly classified. The most frequent misclassification involved contradicted claims being classified as insufficiently supported (n = 32), followed by insufficiently supported claims being classified as supported (n = 28).

Class-specific performance revealed differences in the identification of evidential support and contradiction (Fig. 3d). The Supported class achieved the highest recall (0.840) and F1 score (0.743), with a precision of 0.667. The Contradicted class achieved the highest precision (0.871) but the lowest recall (0.540), yielding an F1 score of 0.667. The Insufficiently supported class exhibited a precision of 0.627, recall of 0.690, and F1 score of 0.657.

### Performance across evidence verification criteria

The full CGV framework was evaluated on a controlled benchmark comprising 50 original claims and 50 corresponding perturbed claims using three verification criteria (Fig. 3e). Under the strict error detection criterion, CGV identified 24 of the 50 perturbed claims without flagging any original claims. This yielded a precision of 1.000, recall of 0.480, F1 score of 0.649, and accuracy of 0.740.

Extending the detection criterion to include insufficiently supported and unverified claims increased the number of detected perturbations from 24 to 47. Of the 26 perturbed claims missed under the strict criterion, 23 (88.5%) were additionally identified under the broad criterion. Recall consequently increased from 0.480 to 0.940, while precision decreased from 1.000 to 0.839 as nine original claims were also flagged. The broader criterion increased the F1 score from 0.649 to 0.887 and accuracy from 0.740 to 0.880.

For true support detection, CGV correctly identified 41 of the 50 original claims as supported, while three perturbed claims also received a Supported verdict. This yielded a precision of 0.932, recall of 0.820, F1 score of 0.872, and accuracy of 0.880. Collectively, these results demonstrate how the inclusion of claims lacking sufficient evidence affected the balance between the detection of perturbed claims and the retention of original claims.

### Evidential support across large language models and medical claim types

We applied CGV to medical responses generated by three LLMs to examine how evidential support varied across models and claim types. A total of 274 atomic claims were extracted from 30 responses, of which 229 (83.6%) were eligible for evidence verification. The numbers of evaluable claims were 70 of 70 for GPT, 84 of 100 for Claude, and 75 of 104 for DeepSeek. Across all evaluable claims, 167 (72.9%) were supported, 56 (24.5%) were insufficiently supported, and six (2.6%) were contradicted by the retrieved evidence (Fig. 4a).

**Figure 4.**
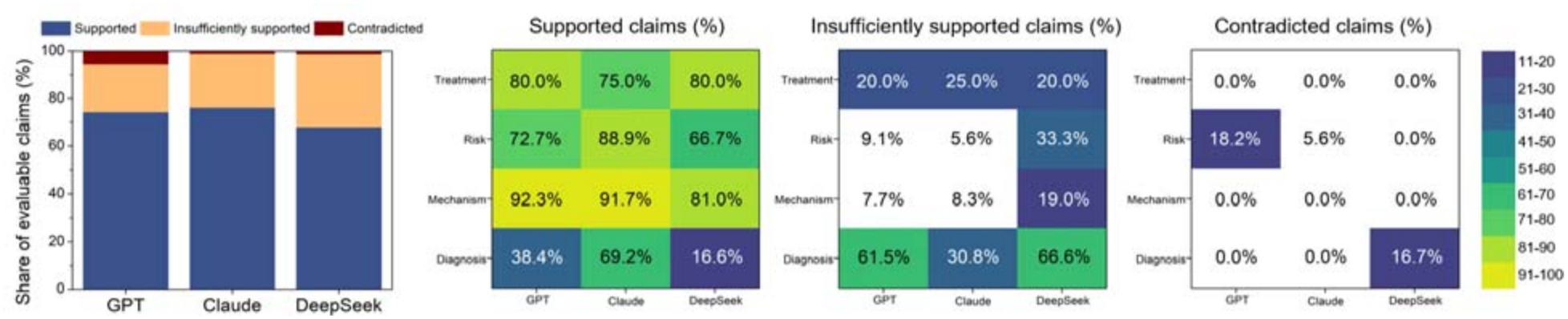
Claim-level evidence verification across three large language models. (a) Overall distribution of evidence classifications among evaluable claims generated by GPT (n = 70), Claude (n = 84), and DeepSeek (n = 75). (b–d) Proportions of supported (b), insufficiently supported (c), and contradicted (d) claims across four medical information categories: treatment, risk, mechanism, and diagnosis (n=178)

The proportion of supported claims was 74.3% (52/70) for GPT, 76.2% (64/84) for Claude, and 68.0% (51/75) for DeepSeek. The corresponding proportions of insufficiently supported claims were 20.0%, 22.6%, and 30.7%, respectively. Contradicted claims accounted for 5.7% of evaluable claims from GPT, 1.2% from Claude, and 1.3% from DeepSeek. Insufficient evidential support was therefore more frequent than explicit contradiction across all three models.

Greater variation in evidential support was observed across medical claim types (Fig. 4b). Among the four selected claim types, claims concerning mechanisms exhibited the highest proportions of evidential support across all three models. Treatment claims showed relatively consistent support, ranging from 75.0% to 80.0%. In contrast, diagnosis claims exhibited the lowest proportions of evidential support for all three models, with values of 38.4% for GPT, 69.2% for Claude, and 16.6% for DeepSeek. The difference between the highest and lowest model-specific proportions was greatest for diagnosis claims (52.6 percentage points).

The distribution of insufficiently supported and contradicted claims also varied across claim types (Fig. 4c,d). Diagnosis claims exhibited the highest proportions of insufficient evidential support in GPT (61.5%), Claude (30.8%), and DeepSeek (66.6%). Explicit contradictions were concentrated in risk claims, which accounted for five of the six contradicted claims across the three models. The remaining contradiction occurred in a diagnosis claim generated by DeepSeek. No explicit contradictions were identified among treatment or mechanism claims. Given the limited number of responses and differences in evaluable claim counts, these comparisons were interpreted descriptively.

## Discussion

The reliability of medical information generated by large language models depends partly on the ability of evaluation methods to identify errors within otherwise well-supported responses. In this study, claim-level verification identified a greater proportion of injected errors than sentence-level verification when both approaches were provided with identical evidence. The magnitude of this difference also varied according to the criteria used to flag statements for review. These findings demonstrate that the assessment of medical responses is influenced by both the granularity of evaluation and the interpretation of evidential support.

Previous approaches to factuality evaluation have demonstrated the utility of decomposing generated text into independently verifiable claims and assessing the proportion supported by external evidence[16–21]. Our findings extend this approach by examining whether individual errors are detected when the same information is evaluated at different levels of granularity. In the fixed-evidence experiment, claim-level verification detected 44 of the 50 errors missed by sentence-level evaluation (Fig. 2c). One possible explanation is that evidence supporting the principal assertion of a sentence may influence the overall judgment when other components contain inaccurate details. Evaluating these components separately allows each assertion to be assessed against the available evidence, reducing the potential influence of accompanying statements on its evaluation. The persistence of differences in error detection under identical evidence conditions suggests that the organization of information during verification can contribute to the detection of errors independently of differences in evidence retrieval.

The distinction between contradictory and insufficient evidence was particularly important in determining the effect of evaluation granularity. Under the strict criterion, claim-level evaluation substantially increased the detection of explicit contradictions. Under the broad criterion, the additional increase in recall was relatively small, whereas a substantially greater proportion of provisionally negative sentences was flagged for review (Fig. 2b). This pattern is consistent with the aggregation of individual claim judgments, whereby insufficient support for a single component can affect the classification of an entire sentence. A similar trade-off was observed in the controlled benchmark, in which extending the detection criterion increased recall from 0.480 to 0.940 while reducing precision from 1.000 to 0.839 (Fig. 3e). For applications that prioritize the identification of explicit contradictions, a strict criterion may help limit the number of statements requiring further examination. A broader criterion may be preferable when the objective is to identify potentially unsupported information for subsequent evidence review.

The performance of claim-level verification also depended on the extraction of individual claims and the interpretation of retrieved evidence. Although claim extraction achieved an F1 score of 0.910, the fidelity score of 0.883 indicates that the original meaning was not consistently preserved during decomposition (Fig. 3a). This distinction is particularly relevant to medical statements containing qualifications related to patient characteristics, treatment conditions, or temporal relationships. The omission of such qualifications may alter the scope of a claim and consequently affect its verification. During evidence classification, contradicted claims exhibited the highest precision and the lowest recall among the three classes (Fig. 3d). Of the 100 contradicted reference claims, 32 were classified as insufficiently supported (Fig. 3c). These results indicate that distinguishing explicit contradictions from insufficient evidence remains an important challenge, even when relevant evidence is provided. Further improvements in claim decomposition and evidence interpretation may therefore complement advances in biomedical literature retrieval.

The application of CGV to medical responses revealed differences in evidential support across claim types that were less apparent from the overall model-level distributions (Fig. 4). Among the four selected claim types, mechanistic claims exhibited the highest proportions of evidential support across all three LLMs, whereas diagnostic claims exhibited the lowest. One possible explanation is that mechanistic statements often describe established biological relationships that can be directly evaluated against biomedical literature, whereas diagnostic statements may depend on combinations of clinical findings and patient-specific circumstances that are difficult to establish from individual abstracts. Explicit contradictions were concentrated in risk-related claims, although the small number of such cases limits the interpretation of this finding. These observations illustrate the potential value of examining evidential support across different categories of medical information. In pharmaceutical applications, for example, statements concerning drug mechanisms, therapeutic effects, dosage, and patient eligibility may require different sources of evidence. Claim-level verification could facilitate the separate assessment of these components and help identify information requiring further examination.

Several limitations should be considered. The controlled experiments relied on constructed errors, which may differ in complexity and distribution from errors occurring naturally in LLM-generated responses. The claim extraction audit used AI-generated annotations, and the reference labels were not independently adjudicated by clinical experts. The evaluation of generated responses was also limited to a small set of MedQA questions, with differences in the number of evaluable claims across models. In addition, the model snapshots used to generate the archived responses were unavailable, limiting reproducibility across model versions. The use of PubMed abstracts may have restricted access to information available in full-text articles, clinical guidelines, and regulatory drug labeling. Consequently, insufficient evidential support may reflect limitations in evidence availability, retrieval, or interpretation. Future studies should incorporate independently annotated clinical and pharmaceutical claims, evaluate naturally occurring errors across a broader range of medical topics, and examine whether additional evidence sources improve the verification of context-dependent statements. Expert assessment of the potential clinical consequences of individual errors would further clarify the practical value of claim-level verification.

In conclusion, claim-level verification improved the detection of errors embedded within medical statements under fixed evidence conditions. The extent of this improvement and the proportion of statements flagged for review varied according to the criteria used to interpret evidential support. By linking individual claims to their supporting or conflicting evidence, CGV provides a basis for identifying specific components of medical responses that warrant further examination. These findings support the selection of evaluation granularity and evidence classification criteria according to the intended purpose of medical information verification.

## Methods

### Study design and framework overview

This study is a methodological evaluation using available medical question-answering data and PubMed-indexed biomedical literature. Given a medical question Q and an LLM-generated response A, the response was transformed into atomic claims C={C1, …,Cn}. Each claim was evaluated against retrieved biomedical evidence. The CGV pipeline consisted of claim decomposition, evidence retrieval, and evidence-based verification, as illustrated in Fig. 1. The key algorithms for each stage, including their implementation details and pseudocode, are provided in the Supplementary Information.

### Claim-level decomposition

Medical responses were decomposed into independently verifiable factual statements using GPT-4o-mini. Each atomic claim represented a factual statement that could be evaluated independently against external biomedical evidence. Coreferences were resolved when necessary for independent interpretation. Stylistic statements, nonfactual content, and claims that could not reasonably be evaluated against clinical or healthcare literature were classified as Excluded and omitted from subsequent retrieval and grounding metrics. This exclusion was performed before evidence retrieval to prevent non-factual text from being treated as unsuccessful literature search.

### Evidence retrieval

Claim-specific searches were run within a topic-adaptive, PMID-deduplicated PubMed corpus. BM25 provided lexical retrieval[22], and MedCPT provided biomedical dense retrieval[23]. The ranked lists were fused using RRF[24], and a MedCPT Cross-Encoder reranked the fused candidates. Additional details of PubMed query construction, corpus development, and hybrid retrieval are provided in Supplementary Algorithms S3 and S4.

### Evidence verification

GPT-4o was used as the evidence verification judge. The judge received the target atomic claim, the original medical question for contextual reference, and up to 15 retrieved PubMed evidence documents. Each claim was assigned one of three labels: Supported, when the supplied evidence supported the full claim; Contradicted, when the evidence directly conflicted with a material component of the claim; or Insufficient support (IS), when the available evidence was insufficient, incomplete, or inconsistent for establishing the full claim. IS represents insufficient or conflicting evidence despite the availability of usable retrieved evidence, whereas Unverified represents failure to retrieve usable evidence. This distinction is important because Unverified claims may be addressed by expanding the evidence corpus or improving retrieval, whereas IS claims indicate that, even when relevant evidence is available, the evidence does not provide sufficient and consistent support to safely conclude that the full claim is correct. The judge was instructed to use only the supplied evidence and not unstated background knowledge. Numeric, causal, comparative, temporal, population, dosage, and other material qualifiers were considered during classification. Only PMIDs contained in the supplied evidence could be cited.

The judge returned structured JSON containing the label, confidence, rationale, cited PMIDs, and evidence-level assessments. When no usable evidence was returned for an otherwise evaluable claim, the pipeline assigned Unverified programmatically. Unverified was not generated by the LLM judge and was treated separately from Supported, Contradicted, and IS. The implemented API call did not explicitly specify a temperature value; therefore, no fixed temperature is reported.

The documented primary pipeline used up to 100 sparse and 100 dense candidates, RRF with k = 60, 50 fused candidates for reranking, and up to 15 final evidence documents. Per-abstract and total evidence-context limits were 5,000 and 30,000 characters, respectively, and the judge output limit was 1,200 tokens. The archived full benchmark configuration and its baselines differed in candidate-pool construction. Evidence-context formatting and model specifications are provided in Supplementary Tables S1 and S2, respectively. The evidence verification procedure is described in Supplementary Algorithm S5. Additional comparisons of retrieval configurations and score distributions are provided in Supplementary Table S3 and Supplementary Fig. S1, respectively.

### Evaluation metrics

Let Ce denote the evaluable claims with a usable evidence set after excluding Excluded and Unverified claims.

#### Grounding Rate

The proportion of atomic claims that are explicitly supported by the retrieved biomedical literature

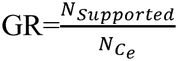

#### Insufficient Support Rate

The proportion of atomic claims for which relevant evidence was retrieved, but the evidence was incomplete, ambiguous, or internally inconsistent, making it unsafe to establish the full claim as supported.

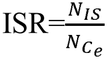

#### Contradiction Rate

The proportion of atomic claims that are explicitly contradicted by the retrieved biomedical literature

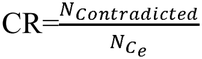

These metrics describe the distribution of Supported, Insufficient Support, and Contradicted outcomes among claims for which the judge received retrieved evidence. For the controlled benchmark, precision, recall, F1-score, and accuracy were calculated using the predefined benchmark labels. Precision reflects the correctness of positive classifications, whereas accuracy reflects the proportion of correctly classified cases across both positive and negative classes.

### Experimental data and evaluation procedures

Ten medical questions were selected from the MedQA-USMLE benchmark [25]. Each question was independently answered by three LLMs (GPT-4o, Claude Sonnet 5, and DeepSeek-V3), yielding 30 responses in total. Across these responses, 274 atomic claims and 80 sentences were identified, and 3,435 evidence records were retrieved across the 229 evaluated claims. A response was considered potentially problematic at the atomic level when at least one claim was classified as Contradicted, Insufficient support, or unverified. A response was considered fully supported at the sentence level only when all verifiable components within the sentence were classified as Supported. Because atomic-level status was generated by the same automated framework and was not independently validated by clinical experts, the sentence-claim comparison was treated as an evaluation-granularity analysis rather than an independent accuracy assessment.

A controlled benchmark was constructed using 50 original claims and 50 corresponding perturbed claims derived from medical information in the evaluation data. Perturbations involved alterations in causal relationships, drug-effect direction, or temporal relationships while preserving linguistic plausibility. Three evaluation criteria were applied to the same benchmark. For strict error detection, perturbed claims were treated as the positive class, and only a Contradicted verdict constituted a positive prediction. For broad non-support detection, the positive reference class remained unchanged, while Contradicted, Insufficiently supported, and Unverified outcomes were treated as positive predictions. For true support detection, original claims were treated as the positive class, and only a Supported verdict constituted a positive prediction. The constructed reference labels were not independently adjudicated by clinical experts.

## Data availability

The medical questions used in this study were obtained from the publicly available MedQA-USMLE benchmark. Biomedical literature was retrieved from PubMed (https://pubmed.ncbi.nlm.nih.gov/). The processed datasets and evaluation results generated during this study are available from the corresponding authors upon reasonable request.

## Code availability

The algorithms underlying the Claim-Level Grounding Verification framework are described in the Supplementary Information. The implementation code used for data processing, evidence retrieval, and performance evaluation is available from the corresponding authors upon reasonable request.

## Author contributions

H.Y. and S.C. contributed equally to this work. H.Y. and S.C. contributed to conceptualization, methodology, formal analysis, investigation, and writing of the original manuscript. H.Y. contributed to software development and data processing. S.C. contributed to validation, data interpretation, visualization, and manuscript preparation. J.J. and S.B. contributed to supervision, critical review, and editing of the manuscript. All authors reviewed and approved the final manuscript.

## Ethics approval and consent to participate

This study was conducted using publicly available medical question-answering datasets, published biomedical literature, and computationally generated responses. No human participants were recruited, and no identifiable patient information or individual-level clinical records were collected or analyzed. Accordingly, institutional review board (IRB) approval and informed consent were not required.

## Consent for publication

Not applicable.

## Clinical trial registration

Not applicable.

## Data Availability

The medical questions used in this study were obtained from the publicly available MedQA-USMLE benchmark (https://github.com/jind11/MedQA). Biomedical literature was retrieved from PubMed (https://pubmed.ncbi.nlm.nih.gov/). The processed datasets, model-generated responses, claim-level annotations, and evaluation results generated during this study are available from the corresponding authors upon reasonable request.

https://pubmed.ncbi.nlm.nih.gov/

---

**Table 1.** Methodological comparison of hallucination detection approaches.

| Evaluation Method | Granularity | Biomedical Literature | Hybrid Retrieval | Claim Level Verification | Reference |
|---|---|---|---|---|---|
| Standard LLM judge | Sentence | △ | X | X | [7, 8] |
| SelfCheckGPT | Sentence | X | X | X | [9] |
| HaluEval | Sentence/ response | X | X | X | [10] |
| RAG-Based Judge (RAGAs, ARES) | Sentence | △ | X | △ | [11,12] |
| Sentence-level Judge (TRUE) | Sentence/ document | △ | △ | X | [13] |
| Atomic factuality/evidence-based evaluators | Atomic Claim | △ | △ | O | [16, 17, 18] |
| Proposed CGV | Atomic Claim | O | O | O | This Study |

