## Supplementary Materials for "Effects of claim-level verification on error detection in medical responses generated by large language models"

*Corresponding authors: bsy7863@skku.edu, jeyunjo@skku.edu

|  | **Table of Contents** | **Page** |
| --- | --- | --- |
| **1.** | **Supplementary Tables and Figures** | **S4** |
|  | **Table S1**: Evidence-context formatting | S4 |
|  | **Table S2**: Language models and their respective functions in the CGV framework | S5 |
|  | **Table S3**: Ablation study of evidence retrieval components | S6 |
|  | **Figure S1**: Distribution of BM25 retrieval scores and MedCPT similarity scores across evidence classifications | S7 |
| **2.** | **Materials and Methods** | **S8** |
|  | Study data and used LLMs | S8 |
| **3.** | **Algorithms** | **S9** |
|  | **Algorithms S1**: CGV overview | S9 |
|  | **Algorithms S2**: Atomic claim decomposition | S10 |
|  | **Algorithms S3**: PubMed search planning and corpus construction | S11 |
|  | **Algorithms S4**: Hybrid evidence retrieval and reranking | S12 |
|  | **Algorithms S5**: Evidence-constrained claim verification | S13 |

**1. Supplementary Tables and Figures**

**Table S1.** Evidence-context formatting

| Parameter | Current implementation |
| --- | --- |
| Final evidence documents | Up to 15 per claim |
| Nominal abstract limit | 5,000 characters per document |
| Total evidence context | 30,000 characters per claim |
| Dynamic per-document cap | min(5,000, 30,000 divided by number of evidence documents), lower bound 500 |
| 15-document case | Approximately 2,000 characters per document |
| Truncation behavior | Beginning and end of the abstract are retained |

The final evidence set can contain up to 15 documents. To control prompt size while retaining the beginning and conclusion of long abstracts, the implementation applies both per-document and total-context limits.

**Table S2.** Language models and their respective functions in the CGV framework

| Prompt component | Specification |
| --- | --- |
| Claim decomposition | GPT-4o-mini; converts responses into atomic, independently verifiable claims. |
| PubMed query planning | GPT-4o-mini; generates topic-level and claim-level search plans and semantic queries. |
| Evidence judgment | GPT-4o; evaluates the claim only against the supplied PubMed evidence. |

**Table S3**. Ablation study of evidence retrieval components

| **Config.** | **N** | **SP** | **SR** | **SF1** | **SA** | **BF1** | **BA** | **TS-F1** | **TS-A** | **SF1** | **SA** | **BF1** | **BA** | **TS-F1** | **TS-A** |
| --- | --- | --- | --- | --- | --- | --- | --- | --- | --- | --- | --- | --- | --- | --- | --- |
| BM25 | 100 | 1.000 | 0.320 | 0.485 | 0.660 | 0.826 | 0.810 | 0.791 | 0.810 | 0.485 | 0.660 | 0.826 | 0.810 | 0.791 | 0.810 |
| MedCPT | 100 | 1.000 | 0.360 | 0.529 | 0.680 | 0.833 | 0.820 | 0.804 | 0.820 | 0.529 | 0.680 | 0.833 | 0.820 | 0.804 | 0.820 |
| BM25+MedCPT | 100 | 0.722 | 0.650 | 0.6842 | 0.760 | 0.934 | 0.920 | 0.897 | 0.920 | 0.6842 | 0.760 | 0.934 | 0.920 | 0.897 | 0.920 |
| BM25 + MedCPT + RRF | 100 | 1.000 | 0.380 | 0.551 | 0.690 | 0.849 | 0.840 | 0.830 | 0.840 | 0.551 | 0.690 | 0.849 | 0.840 | 0.830 | 0.840 |
| BM25 + MedCPT+ RRF w/o reranking | 100 | 0.722 | 0.650 | 0.684 | 0.760 | 0.927 | 0.910 | 0.883 | 0.910 | 0.684 | 0.760 | 0.927 | 0.910 | 0.883 | 0.910 |
| BM25 + MedCPT +RRF +Top-5 | 100 | 0.743 | 0.650 | 0.693 | 0.770 | 0.957 | 0.950 | 0.940 | 0.950 | 0.693 | 0.770 | 0.957 | 0.950 | 0.940 | 0.950 |
| BM25 + MedCPT +RRF +Top-15 | 100 | 0.714 | 0.625 | 0.668 | 0.750 | 0.941 | 0.930 | 0.911 | 0.930 | 0.668 | 0.750 | 0.941 | 0.930 | 0.911 | 0.930 |
| Proposed Pipeline | 100 | 1.000 | 0.480 | 0.649 | 0.740 | 0.887 | 0.880 | 0.872 | 0.880 | 0.649 | 0.740 | 0.887 | 0.880 | 0.872 | 0.880 |

^a^Abbreviations: SP, strict precision; SR, strict recall; SF1, strict F1-score; SA, strict accuracy; BF1, broad non-support F1-score; BA, broad non-support accuracy; TS-F1, true-support F1-score; TS-A, true-support accuracy.

**Fig. S1** Distribution of BM25 retrieval scores and MedCPT similarity scores across evidence classifications **(a)** Scatter plot of BM25 scores and MedCPT similarity scores for supported, insufficiently supported, and contradicted claims. **(b–d)** Two-dimensional frequency distributions of **(b)** supported, **(c)** contradicted, and **(d**) insufficiently supported claims (n = 500 per class). The color scale indicates the number of observations per bin.

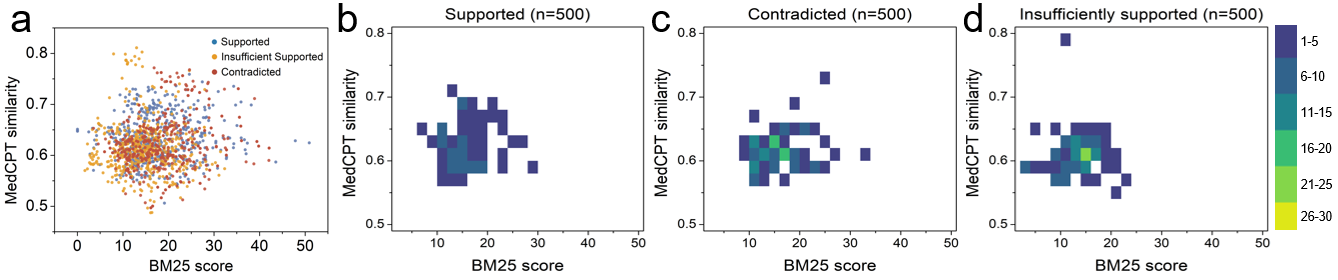

**2. Materials and Methods**

**Study data and used LLMs**

Ten medical questions were selected from the MedQA-USMLE benchmark. Each question was independently answered by three LLMs (GPT-4o, Claude Sonnet 5, and DeepSeek-V3), yielding 30 responses in total. The response is the primary input to CGV; the atomic claim is the primary unit of analysis.

**3. Algorithms**

**Algorithm S1.** CGV overview

Input: medical question Q and generated response A
Output: claim-level evidence-grounding labels and response/model metrics

1. Decompose A into atomic biomedical claims.
2. Determine whether each claim is suitable for external literature verification.
3. Exclude non-evaluable claims before retrieval.
4. Generate topic-level and claim-specific PubMed search plans.
5. Construct a topic-adaptive PubMed evidence corpus.
6. For each evaluable claim, retrieve documents using BM25 and MedCPT.
7. Fuse sparse and dense rankings with reciprocal rank fusion (RRF).
8. Rerank the fused candidate pool with a MedCPT Cross-Encoder.
9. Supply the final evidence set to an evidence-constrained GPT-4o judge.
10. Assign SUPPORTED, CONTRADICTED, or IS; assign UNVERIFIED
 programmatically when no usable evidence is retrieved.
11. Aggregate claim-level outcomes into grounding metrics.

**Algorithm S2.** Atomic claim decomposition

**Input**: topic T, question Q, response A

**Output**: claims C = {C1, ..., Cn}

1. Submit T, Q, and A to GPT-4o-mini.

2. Split statements containing multiple independent propositions.

3. Preserve population, condition, comparison, direction, timing,

dosage, numerical values, and uncertainty.

4. Resolve pronouns or vague references when the antecedent is clear.

5. Do not add information absent from A.

6. Assign each claim:

claim text, source span, claim type,

is_evaluable, and exclusion reason.

7. Set is_evaluable = false for:

a. case-specific observations merely repeated from Q;

b. rhetorical or meta statements;

c. non-factual conversational statements;

d. generic advice without a biomedical proposition.

8. Deduplicate repeated claims.

9. Pass only evaluable claims to search planning and retrieval.

Generated responses were decomposed with GPT-4o-mini. The decomposition prompt requires one proposition per claim, preservation of clinically material qualifiers, and explicit resolution of recoverable references. Claims that are not appropriate targets for external biomedical-literature verification are marked Excluded before retrieval.

**Algorithm S3.** PubMed search planning and corpus construction

**Input**: topic T, questions Q, evaluable claims C

**Output**: topic corpus K

1. Generate a topic-level PubMed Boolean query and a fallback query.

2. Generate a claim-level primary and fallback query for each Ci.

3. Generate a concise semantic_query for each Ci.

4. Add hasabstract[text] and english[lang] filters when absent.

5. Execute the topic-level query (maximum 300 records).

6. Execute each claim-level query (maximum 80 records per claim).

7. If the primary query returns fewer than 8 usable records,

execute its fallback query.

8. Merge topic-level and claim-level records within the topic.

9. Deduplicate records by PMID.

10. Index the resulting title + abstract corpus for retrieval.

The implementation uses two complementary search-planning levels. A broad topic-level plan defines the medical scope of the PubMed corpus, while claim-level plans provide focused searches for individual atomic claims. Both plans use GPT-4o-mini. PubMed queries are constrained to records with abstracts and English-language records.

**Algorithm S4.** Hybrid evidence retrieval and reranking

**Input**: evaluable claim Ci, topic corpus K, semantic_query qi

**Output**: ranked evidence Di

1. Tokenize title + abstract of all documents in K for BM25.

2. Retrieve the top 100 documents using BM25 with qi.

3. Encode all corpus articles with the MedCPT Article Encoder.

4. Encode qi with the MedCPT Query Encoder.

5. Retrieve the top 100 dense candidates by similarity.

6. Fuse the sparse and dense rankings:

RRF(d) = Σ_m 1 / (60 + rank_m(d))

7. Retain the top 50 documents by RRF score.

8. Score the 50 candidates using the MedCPT Cross-Encoder.

9. Retain the top 15 documents after reranking.

10. Pass these documents to the evidence judge.

For each evaluable claim, retrieval is performed within the topic-specific corpus. BM25 provides lexical matching, whereas MedCPT provides biomedical semantic retrieval. Their ranked lists are combined by reciprocal rank fusion.

In the complete retrieval configuration, the top 50 RRF candidates are reranked and reduced to 15 evidence documents. In the ablation configurations, the corresponding top 15 results from BM25-only, MedCPT-only, or BM25 + MedCPT + RRF are supplied directly as evidence, as specified in the main manuscript.

**Algorithm S5.** Evidence-constrained claim verification

**Input**: claim Ci, question Qi, evidence Di

**Output**: Yi ∈ {SUPPORTED, CONTRADICTED, IS, UNVERIFIED}

1. If Di is empty, assign UNVERIFIED programmatically.

2. Otherwise, provide Ci, Qi, and Di to GPT-4o.

3. Instruct the judge to use only the supplied PubMed evidence.

4. Evaluate the complete claim, including material:

numeric, causal, comparative, temporal,

population, and dosage qualifiers.

5. SUPPORTED:

supplied evidence supports the full claim and does not directly contradict a material component.

6. CONTRADICTED:

supplied evidence directly conflicts with a material component.

7. INSUFFICIENT SUPPORT:

evidence is retrieved, but it is incomplete, ambiguous, inconsistent, or otherwise insufficient to establish the full claim.

8. Retain only PMIDs present in the supplied evidence.

9. Return structured judgment with confidence, rationale,

cited PMIDs, and evidence-level assessments.

GPT-4o serves as the evidence-verification judge. The judge receives the atomic claim, the original medical question for contextual reference only, and the retrieved PubMed evidence. The original question is not treated as evidence.
